# Dose-/time- escalation and safety of an outpatient controlled human *Staphylococcus aureus* skin infection model in the United Kingdom: The STARS study protocol

**DOI:** 10.64898/2026.12.21.26370848

**Authors:** Matthew Beaumont, Otto C. Willan, Wankumbu Chisala, Yujie Ni, Phil Hope, Daniel R. Stevens, Priya Lata, Nikki Smith, Xinxue Liu, Lucy Urwin, Thomas C. Darton

## Abstract

**Introduction:** *Staphylococcus aureus* is a leading opportunistic human pathogen and the predominant cause of bacterial skin and soft tissue infections (SSTI) worldwide. Rates of *S. aureus* SSTI (SaSSTI) are increasing and with the advancing threat of antimicrobial resistance and consistently poor clinical outcomes after invasive infection, new prevention and treatment approaches are urgently needed. The STARS study aims to establish a controlled human infection model for *S. aureus* to characterise the earliest human responses to localised skin infection, providing a novel platform to develop and evaluate new interventions for SaSSTI.

**Methods and analysis:** Up to 60 healthy participants aged 18-55 years will be enrolled into this dose-/time- escalation and safety study. After nasal and skin decolonisation, participants will receive microneedle epidermal abrasion of the anterior forearm and challenge with a well-characterised methicillin-sensitive *S. aureus* strain, herein termed SAUCHAL16. SAUCHAL16, belonging to sequence type (ST) 45, is a widely circulating strain in UK adults associated with colonisation and infection. *S. aureus* ST45 is encountered worldwide and contains globally relevant methicillin-resistant *S. aureus* (MRSA) lineages including USA600, ST45-MRSA-IV and -V. The study primary objective is to determine the dose of SAUCHAL16 (colony-forming units) and duration of exposure required to produce local infection in 60-75% of participants. The co-primary objective is to assess the safety and tolerability of this model. Continual Reassessment Methodology will be utilised to conduct the dose/time finding and escalation plan and to minimise the exposure and risk to participants. Secondary objectives include characterisation of the microbiological, clinical and immunological responses to *S. aureus* challenge. Exploratory objectives will assess infection related changes in the skin architecture and the experience and motivations of participants.

**Ethics and dissemination:** Ethical approval has been granted by NHS HRA (North East – Tyne and Wear South Research Ethics Committee, 26/NE/0175). Dissemination will include participant and public engagement, conference presentations and peer-reviewed publications and open-access repository.

Trial registration number: ISRCTN38860497

**ARTICLE SUMMARY:** *Strengths and limitations of this study:*

- This human challenge study utilises a well characterised *S. aureus* strain, SAUCHAL16. This strain is sequence type 45: a globally distributed lineage which includes both methicillin sensitive *S. aureus* (MSSA) and methicillin resistant *S. aureus* (MRSA) and is commonly found in contemporary hospital and community surveillance studies as causing both human colonisation and infection.
- Like previous controlled human infection models (CHIM) [1], the Continual Reassessment Method (CRM) will guide dose selection decisions, however this approach has been extended to also encompass duration of exposure. The CRM method increases the efficiency of selecting the likely correct challenge dose and duration over using a traditional rule based design [1].
- A microneedle abrasion approach to creating breaks in the stratum corneum is a novel approach, previously untested in human challenge research but tolerated and accepted in preparatory clinical studies.
- To limit the extent and severity of participant’s skin and soft tissue infections, treatment will be provided at an early stage in the clinical course. This early treatment and infection termination may limit the full characterisation of the host response to infection seen in clinical settings.
- In this initial dose/time finding study, eligibility criteria focus on recruitment of UK healthy adults without pre-existing comorbidities. The observed responses to *S. aureus* exposure in this cohort may be different and unrepresentative of other populations, namely those most in need of new measures for *S. aureus* infection prevention (people with comorbidities or immunosuppression, people post-surgery, infants and older adults).

## INTRODUCTION

*Staphylococcus aureus* is an opportunistic human pathogen and a leading cause of skin and soft tissue infections (SSTI) worldwide [2,3]. *S. aureus* SSTIs (SaSSTI) are one of the most common infections encountered in clinical practice and the resulting clinical syndromes are diverse, ranging from superficial, localised infections such as impetigo, pyoderma and simple cellulitis to more complex, invasive infections such as infective endocarditis, osteoarticular and bloodstream infection [4,5].

The global incidence of SSTI has been estimated at 147 million cases annually with pyoderma representing the majority [6]. In the UK, there are approximately 7,325,413 presentations with cellulitis to primary and secondary care each year and in a significant proportion of these patients, episodes of SSTI recur [3,7,8]. Globally, the incidence of SSTIs are increasing thought to be due to the advance of AMR, the effects of climate change and increasing populations of vulnerable individuals [6].

Our challenge strain, termed SAUCHAL16, is sequence type 45 (ST45), a diverse, globally distributed lineage including both methicillin sensitive *S. aureus* (MSSA) and methicillin resistant *S. aureus* (MRSA). ST45 *S. aureus* is found in both hospitals and the community, primarily as a human-associated clone causing colonisation and infection [9]. Globally, it is one of the commonest and most clinically significant *S. aureus* lineages [9].

*S. aureus* persistently colonises 25-30% of healthy adults as a harmless commensal species but if the skin barrier becomes compromised, *S. aureus* can invade due to disruption of the epidermis and cause SaSSTI. Previous studies have shown that infection is most commonly caused by an individual’s colonising strain [10].

Numerous local and systemic risk factors for SSTI have been described [11,12]. These include conditions that disrupt the skin barrier, such as trauma, surgery, leg ulceration, chronic fungal infections and atopic skin disorders [13]. Additionally, vascular and microvascular changes are associated with reduced resilience to SSTI including lymphoedema, diabetes mellitus and chronic venous insufficiency [12]. Obesity and the use of oral corticosteroids have also been shown to confer an increased risk of SSTI in addition to nicotine consumption, alcohol excess and low socioeconomic status [11,14].

Treating SSTIs presents a major financial burden to healthcare systems. In the UK, the cost to the NHS of treating cellulitis has been estimated at £571,086,752 per year [7]. In the USA, community acquired cases of *S. aureus* infection incur an estimated 13.8$ billion per year and treating ambulatory cases of cellulitis is estimated to cost 3.7$ billion annually [13,15].

Treating *S. aureus* blood stream infections (BSI) and associated complicated staphylococcal infection is a key driver of antibiotic use and healthcare expenditure [16]. Antimicrobial resistant (AMR) *S. aureus,* largely methicillin resistant *Staphylococcus aureus* (MRSA), is correlated with increased morbidity, mortality and higher treatment costs [17].

The serious public health threat of AMR *S. aureus*, a global high-priority pathogen, necessitates novel approaches for the prevention and treatment of *S. aureus* infection [17].

Numerous efforts to develop a *S. aureus vaccine* have failed despite encouraging results from pre-clinical trials [16,18,19]. Several promising candidate vaccines have reached later stage clinical testing (phase 2b/3) before demonstrating lack of efficacy or futility [16,18,20,21]. These costly trial failures have highlighted the limitations of animal models, particularly murine studies in modelling human infection and bacterial immune evasion strategies [22–24]. *S. aureus* virulence factors produce effects in humans that are attenuated in mice and there are also key differences in skin anatomy and skin immune cell compositions including local resident memory T-cells populations [25–27]. Additionally, frequent early life *S. aureus* exposures in humans, which are not typically seen in mice, leads to lifelong imprinting of the immune system [18,28].

A controlled human infection model (CHIM) for *S. aureus* is therefore highly desirable and could accelerate vaccine development through the understanding of key early human responses to skin infection and the establishment of a reproducible platform to test further candidate vaccines.

There has been a longstanding interest in the experimental human skin infection to better understand *S. aureus* pathogenesis and host susceptibility. In early experimentation in the 19^th^ century, Garré and Bockhart deliberately inoculated their own skin with *S. aureus* and induced a carbuncle and folliculitis respectively [29]. Later in 1957, Elek & Conen evaluated the minimum infectious dose necessary to cause purulent infection in human volunteers and established that this was lower in the presence of a foreign body suture [30]. The potential for a successful *S. aureus skin* CHIM has been demonstrated by previous studies conducted in the 1970’s in Philadelphia, USA. Singh and colleagues consistently induced infection in healthy human skin by the application of a non-typable *S. aureus* isolate to the forearm (after ethanol disinfection) and covering with a polythene dressing for 6 days [31]. They demonstrated a dose-dependent clinical infection severity and attack rate, with a dose range of 40 organisms to 1×10^7^ colony forming units (CFU), and an attack rate 20 to 100% [31].

They struggled however to definitively prove these clinical infections were caused by *S. aureus* using microbiological culture of pus and biopsy samples. Presently, modern molecular diagnostic methods have enhanced the ability to detect *S. aureus* and therefore the contemporary landscape for a successful skin challenge model is improved.

To address the critical knowledge gap in understanding human-staphylococcal interactions, the STARS study aims to characterise the earliest human responses to *S. aureus* epidermal bacterial invasion. By developing a safe, reproducible and acceptable model of localised *S. aureus* skin infection, this study will establish a novel platform to develop and evaluate new interventions for SaSSTI.

## METHODS AND ANALYSIS

### Study design

*Staphylococcus aureus:* early human responses to skin infection (STARS) is a single centre, outpatient, ambulatory CHIM study. This prospective study aims to describe the infectious dose and duration of exposure of *S. aureus* SAUCHAL16 needed to develop localised skin infection in 60-75% of healthy adult volunteers, when challenged following microneedle epidermal abrasion. For the full study objectives see Online Supplemental Table 1. Up to 60 eligible, healthy adult volunteers will be enrolled after giving informed consent. The study will be undertaken at Sheffield Teaching Hospitals NHS Foundation Trust (Department of Infection and Tropical Medicine) and the University of Sheffield (Skin Barrier Research Facility). The study is expected to commence with participant recruitment and pre-screening in December 2026, with an anticipated conclusion in December 2028.

### Patient and public involvement

Involvement of patients and the public has been incorporated into this study through development of a local Skin Infection Patient and Public Involvement and Engagement (PPIE) group. Providing expertise through lived experience of SSTI, previous research studies and/or challenge studies, this group has ensured the study objectives are relevant to the public. They have aided the selection of the study interventions and the challenge methods. The group has advised on participant considerations such as transport and determined the appropriateness of payment and reimbursement. The group has co-designed the study materials including participant information sheet, informed consent form, consent quiz, advertisement poster and plain English summary to ensure accessibility, readability and that language and images used are inclusive.

### Challenge strain selection and manufacture

SAUCHAL16 was first isolated from a patient with impetigo at Sheffield Teaching Hospitals by bacterial culture of a skin swab. This clinical strain has a favourable antibiogram and is sensitive to multiple, common anti-staphylococcal antimicrobials. This includes topical agents (fusidic acid, mupirocin) and oral and intravenous antibiotics (flucloxacillin, doxycycline, erythromycin and teicoplanin), allowing a range of possible therapeutic options. SAUCHAL16 is ST45, spa type t065 and is representative of circulating strains involved in human colonisation and infection. This strain also encodes major recent vaccine antigen candidates [16].

SAUCHAL16 harbours virulence factors thought to be important for allowing adhesion and infection, which has been demonstrated using genotypic and phenotypic assays, but lacks Panton Valentine Leucocidin (PVL) and Staphylococcal toxic shock syndrome toxin (TSST-1). The challenge strain has been manufactured to GMP-like standard (Clinical Biomanufacturing Facility, Oxford), has been prepared in a formulation that is suitable for extended storage at -80°C and is safe for application in humans. The process of strain selection and characterisation will be described in more detail elsewhere before the start of the study. SAUCHAL16 has been deposited with the National Collection of Industrial Food and Marine Bacteria (NCIMB), reference Number: NCIMB 30672.

### Dose finding

The Continual Reassessment Method (CRM) will be utilised to guide dose and time exposure selection decisions. To determine the necessary infectious dose, challenge will be conducted using up to and including 1×10^5^ to 1×10^9^ CFU of SAUCHAL16, with a duration of exposure of 15- 60 minutes to determine an attack rate of 60- 75%. Dose escalation and de-escalation decisions will be made based on the primary outcome measure, in consultation with the data safety monitoring committee (DSMC). The DSMC will be provided with a report after every 5 participants are challenged (Figure 1).

**Figure 1.**
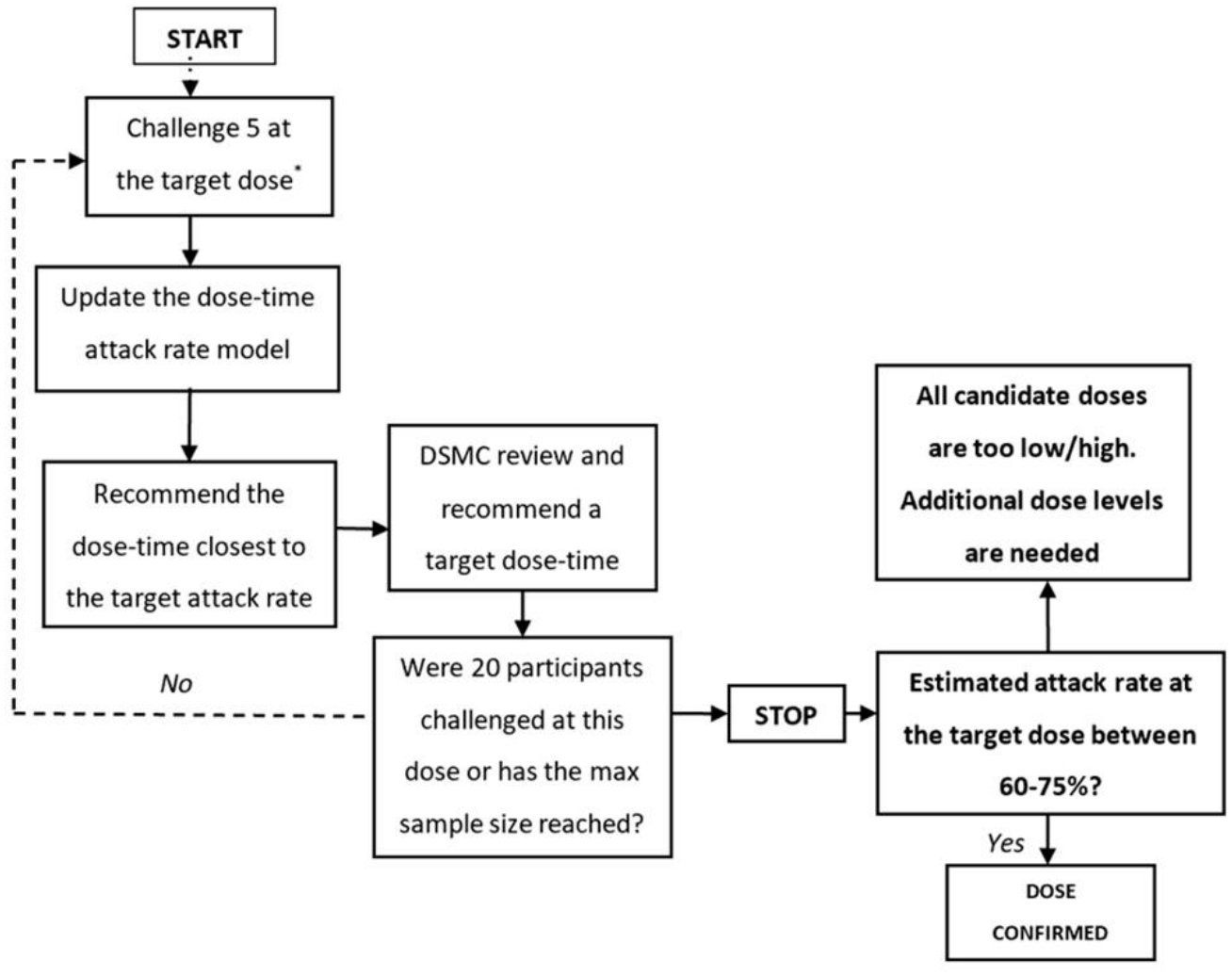
Decision making algorithm for dose-time alteration. *The starting dose will be 1×10^5^ CFU/mL. DSMC, data safety and monitoring committee.

### Recruitment and eligibility

Participants will be invited to volunteer for the study through various advertising strategies. This includes advertisements on the study website, social media, newsletters and posters displayed at the University of Sheffield and Sheffield Teaching Hospitals. Members of volunteer databases will be invited by email and direct mail out where prior consent has been given to be contacted about taking part in clinical research.

Participants who are between 18 and 55 years of age, in good health and able to provide written informed consent will be eligible for inclusion in this study (Online Supplemental Table 2). A consent quiz will be undertaken to ensure participants have fully understood the nature and risks of the study. Participants with significant comorbidities, particularly those that predispose to severe *S. aureus* infection, will be excluded (Online Supplemental Table 3). Eligibility criteria have been implemented to avoid the enrolment of participants at increased risk of severe *S. aureus* infection and to minimise the risk of secondary cases in vulnerable domestic or occupational contacts (Online Supplemental Table 3).

### Screening

Participants will undergo thorough screening including medical history, physical examination and validated mood assessments (GAD-7/PHQ-9 questionnaires). Full blood counts, serum and urine biochemistry and blood work to exclude common diseases will be performed. Electrocardiogram and echocardiography will be performed to exclude conduction and structural cardiac and valvular abnormalities. Participants with a recent infection or fever, receiving current antibiotics, or that have received recent steroids or vaccines will be temporarily excluded (Online Supplemental Table 4).

### Pre-challenge phase

Following screening, eligible and consenting participants will enter the pre-challenge phase. Participants will be asked to self-collect fortnightly *S. aureus* carriage status swabs at home, starting at least 28 days prior to challenge (Figure 2). 7 days prior to challenge, participants will attend a ‘decolonisation’ visit. At this visit, revalidation of consent will occur, and participants will be then formally enrolled into the study and undergo *S. aureus* decolonisation. A maximum of 120 days will be accepted between initial screening and enrolment into the study. Baseline sampling will be performed including a punch biopsy, microbiopsies and optical coherence tomography for immunological profiling and analyses of the skin architecture (Online Supplemental Table 1, Online Supplemental Table 5). In addition, carriage swabs and stool samples, and microbiome swabs will be performed.

**Figure 2.**
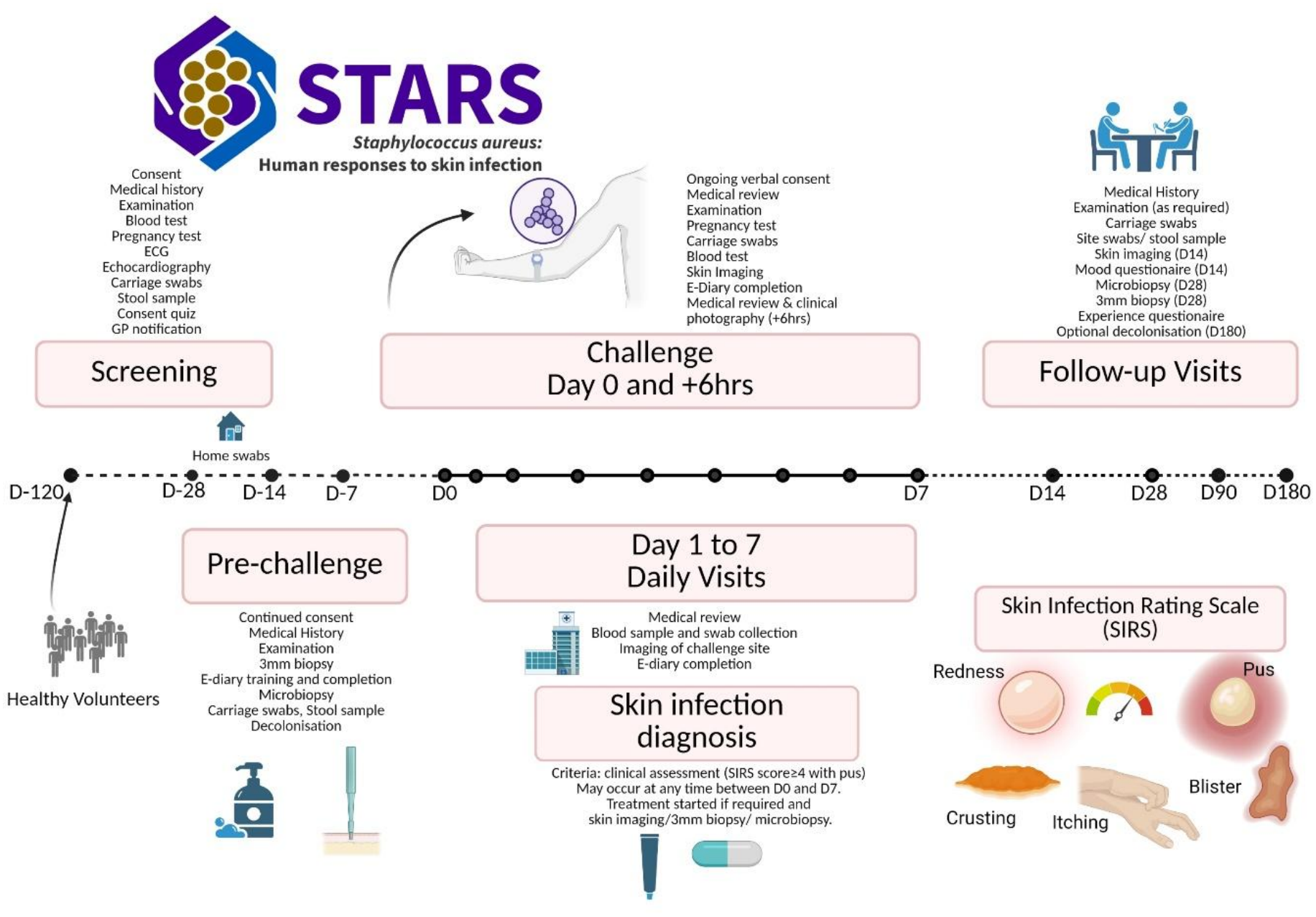
Study flow chart. An overview of the participant journey from screening to day 180 post challenge. Created in BioRender. Darton, T. (2027) https://BioRender.com/j6btn4t.

### Decolonisation

*S. aureus* decolonisation treatment regimens will be issued 7 days prior to the scheduled challenge date (10 days for chlorhexidine plus neomycin containing regimens). First line agents will be mupirocin 2% nasal ointment (applied to both nostrils), three times a day for 5 days and chlorhexidine wash 4% (topically to skin/hair), once a day for 5 days (applied to hair on the first, third and fifth day). Second line agents include chlorhexidine plus neomycin (Naseptin) nasal ointment, 1mg per gram/5mg per gram, four times a day for 10 days and/or octenidine (Octenisan) body wash (topically to skin/hair), once daily for 5 days (applied to hair on at least two days). A nasal agent and a topical skin wash are both required and these agents will be used concurrently. Training and written instructions will be provided for use. Compliance will be monitored using an eDiary reminder system, paper record log and collection and assessment of used packaging.

### Challenge procedures

On study day 0, participants will attend the study site as an outpatient and undergo medical assessment (medical history, vital signs and physical examination) to ensure the absence of temporary exclusion criteria. Pregnancy testing, having been undertaken initially at screening, will be repeated at this challenge visit in participants of childbearing potential. The participant’s forearm will be cleaned with a 70% isopropyl alcohol wipe, and a 32x 125 µm microneedle array (Bio Needle H24 Hydra) will be applied for 1 minute to prepare the challenge site skin. The efficacy of microneedling to facilitate the delivery of bacteria through skin has been demonstrated in animal models and is recognised method of vaccine delivery [32,33]. The microneedle array has been characterised by scanning electron microscopy (SEM) and Energy-dispersive X-ray spectroscopy (EDS) at the University of Sheffield (Figure 3). A bacteria watch (University of Sheffield: School of Chemical, Materials and Biological Engineering and School of Clinical Dentistry) will be applied around the site of epidermal abrasion (Figure 4). The challenge inoculum of SAUCHAL16 (10^5^- 10^9^ CFU/mL) suspended in 100 µL of freezing media will be pipetted onto the enclosed skin surface. The suspension will be kept in place for the allocated duration (15- 60 minutes). Challenge site swabs will then be taken for *S. aureus* culture and molecular quantification and then the site wiped dry using a sterile towel. A loose non-absorbent dressing will be applied over the challenge site and the integrity checked at a follow up visit 6 hours later.

**Figure 3.**
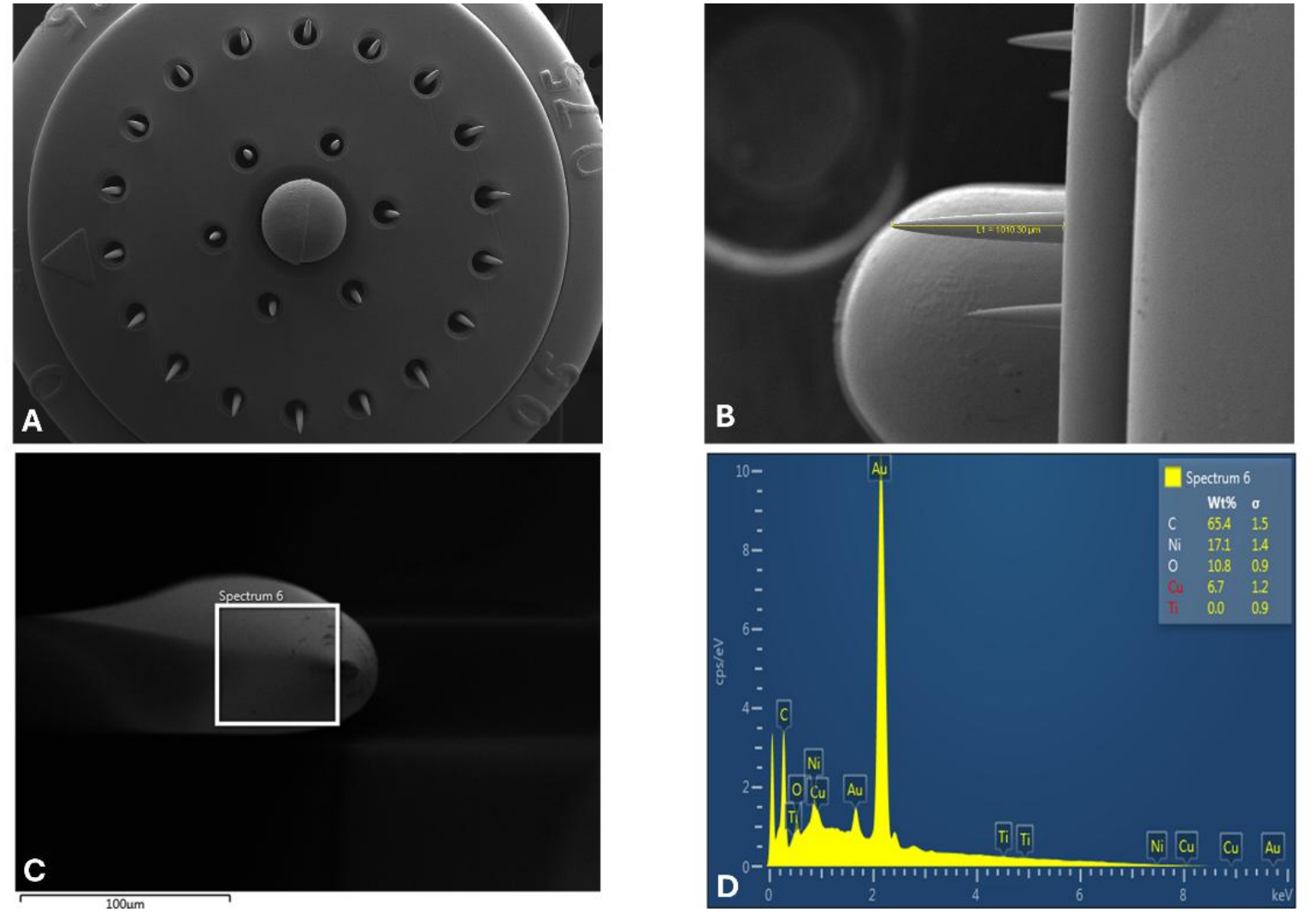
A) Scanning electron microscope (SEM) characterisation image of microneedle array. B) SEM image of an individual microneedle deployed at 1 millimetre length (microneedle tip is approximately 9-12μm in width and the microneedle base is approximately 200μm). C) SEM image of microneedle target region (spectrum 6) for Energy Dispersive X-ray Spectroscopy (EDS) characterisation. D) Results of EDS characterisation of microneedle region (spectrum 6). The microneedle target region consists of a thin titanium coating (Ti) and is otherwise composed of nickel (Ni) and copper (Cu). Carbon (C) and (O) are common contaminants in EDS and gold (Au) is used in sample preparation.

**Figure 4.**
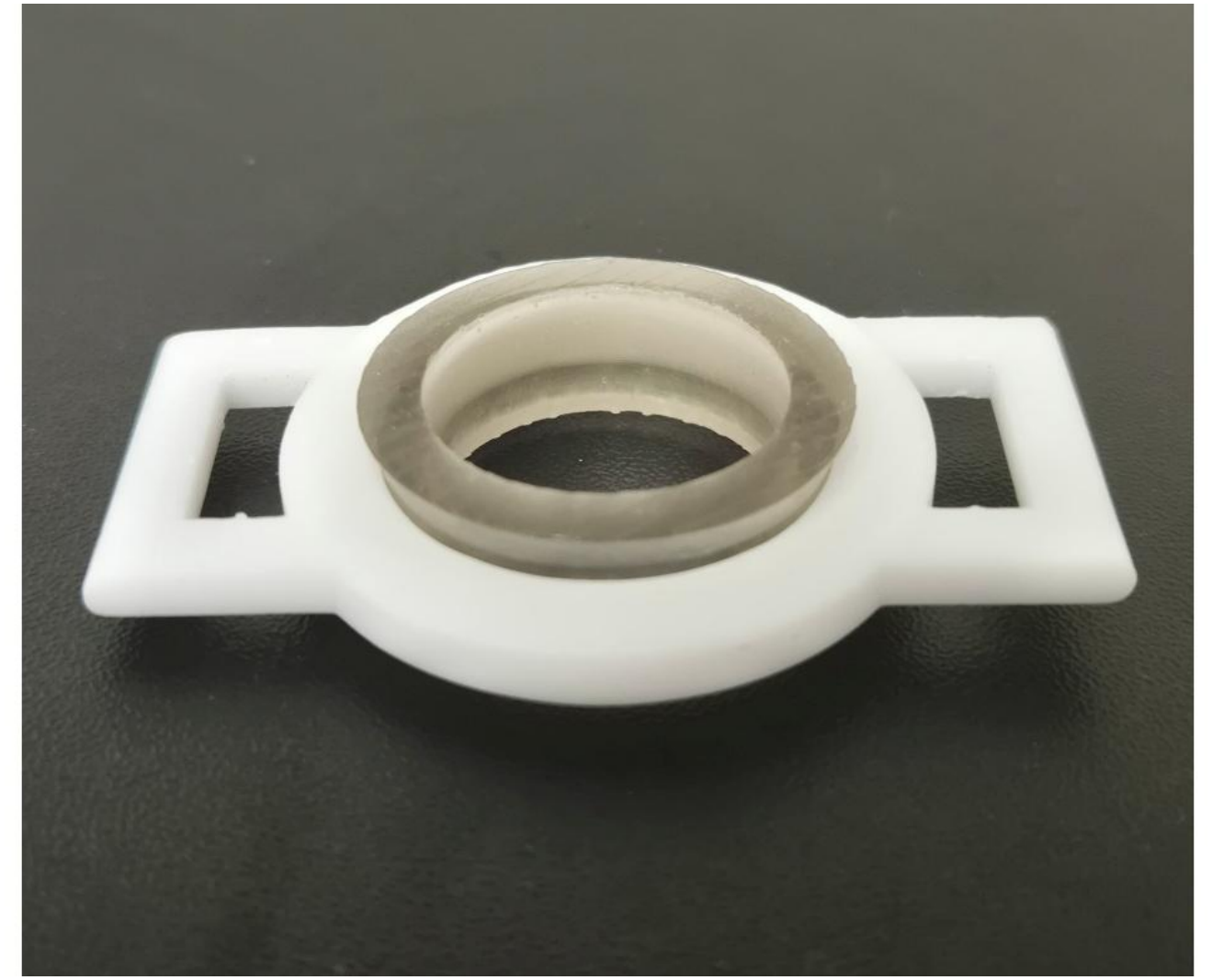
Bacteria watch. A bespoke research tool consisting of autoclavable BioMed white resin outer and BioMed flex 80A resin inner affixed with Velcro straps. Manufactured at the University of Sheffield, School of Chemical, Materials and Biology.

### Challenge phase

The challenge phase visits (D0-D7) will be conducted at the study site. Participants will undergo a daily outpatient review by the clinical study team and additionally complete a daily eDiary. The eDiary will record participant symptoms, home digital temperature monitoring and a daily challenge site photo. Samples will be collected in line with the study sample collection plan (Online Supplemental Table 5). This includes swabs for *S. aureus* culture, PCR and microbial population species diversity, stool carriage samples and skin imaging.

Symptoms will be managed by providing medications including analgesia and antiemetics.

### Skin and soft tissue infection (SSTI) diagnosis

A diagnosis of Sa*SS*TI will be based on objective evidence of local infection at the challenge site, defined using the skin infection rating scale (SIRS) criteria (Table 1). To meet the diagnostic definition, 3 of the 5 signs/symptoms must be present including an exudate/pus score ≥1, and a total score ≥4. Scores meeting criteria for diagnosis will be verified by a second member of the study team. If a diagnosis of SaSSTI is made, the participant will be issued with topical or systemic treatment based on local or systemic signs and symptoms.

**Table 1.** Skin Infection Rating Scale (SIRS) . * In addition to measuring the reaction at the greatest single diameter, the measurement will be recorded as a continuous variable. ** Moderate (Grade 2) itching/pain may also be indicated by use of non-opioid analgesia.

|  | **Absent<br>(Score 0)** | **Mild<br>(Score 1)** | **Moderate (Score 2)** | **Severe (Score 3)** | **Potentially life-threatening<br>(Score 4)** |
|---|---|---|---|---|---|
| **Exudate/pus** | No evidence of exudates or pus | Small amounts of fluid/pus coming from the lesions | Exudate/pus infected area is moderate | Extensive areas infected and there is draining exudates | Emergency room (ER) visit or hospitalization |
| **Crusting** | No evidence of crusting | A few areas have some evidence of crusting lesions | Crusting is present throughout the infected area | Thick crusting appears over the entire impetiginous area | Emergency room (ER) visit or hospitalization |
| **Erythema/<br>Inflammation\*** | Skin tone and colour are normal; no signs of erythema or inflammation | Skin is pink with minimal signs of inflammation (<5 cm diameter) | Skin is red with definite signs of inflammation<br>(5-10cm diameter) | Skin is red and severe inflammation is present (>10cm) | Emergency room (ER) visit or hospitalization |
| **Itching/pain\*\*** | No sign of itching or indication of pain | Some evidence of scratching or rubbing the area is evident and patient reports minor discomfort to touch | Evidence of scratching and participant reports bothersome lesions and/or discomfort with movement | Evidence of extensive scratching and patient reports pain/ discomfort at rest that interferes with daily activities or sleep | Emergency room (ER) visit or hospitalization |
| **Blistering** | No evidence of blisters | Few raised vesicles present on close evaluation | Fluid filled vesicles are obvious and are bothersome to the patient | Extensive area covered with many vesicles which may include large bullous vesicles | Emergency room (ER) visit or hospitalization |

This will occur at one of the scheduled visits or at an unscheduled visit. At diagnosis, sampling will consist of bacterial culture swabs, a punch biopsy, microbiopsies, optical coherence tomography and blood cultures. If a participant develops evidence of severe or complicated *S. aureus* infection after challenge, then urgent outpatient review and/or hospitalisation will be arranged. Participants with *S. aureus* isolated in blood cultures will be admitted to the inpatient infectious diseases ward and treated with intravenous antibiotics as per standard Sheffield Teaching Hospitals antimicrobial guidelines.

### Antimicrobial therapy

If the clinical endpoint for infection is met, topical antibiotics will be provided or oral antibiotics if there are signs of systemic infection. Planned treatments for local infection have been derived from National Institute of Clinical Excellence (NICE) guidelines for non-bullous impetigo [34]. First line therapy will consist of hydrogen peroxide 1% cream, topically, two to three times a day for 5 days. Second line and third line topical alternatives are fusidic acid 2% cream, three times a day or mupirocin 2% cream, three times a day for 5 days respectively.

Systemic treatment with oral antibiotics will consist of flucloxacillin 500mg, orally, four times a day for 5-7 days. Second line agents include clarithromycin 250mg-500mg, orally, twice a day for 5-7 days or doxycycline, orally, 200mg on the first day, then 100mg daily for a total of 5-7 days [12].

Topical treatment will additionally be provided if there is any evidence of localised infection at the challenge site at the final challenge visit (D7) or at participant request if there is clinical evidence of local infection. However, topical treatment will not routinely be provided to participants in the absence of signs of local infection.

### Follow up

Participants will undergo a further phase of follow up with in-person visits scheduled on day 14, 28, 90 and 180 (Figure 2). Follow up optical coherence tomography, punch biopsies and microbiopsies will be conducted. A total of 3 participant experience and motivation questionnaires will be completed during the study, concluding at the final visit on day 180.

### Infection prevention and control

Participants will be advised on infection prevention and hygiene measures to maintain during the challenge phase and whilst they have active lesions to minimise the risk of secondary infections occurring. They will be advised on hand hygiene, covering infected lesions, avoiding sharing personal items and communal spaces (i.e. gym, sauna and pools) and steps to prevent fomite transmission in the household.

Volunteers with vulnerable household or occupational contacts will be excluded from participation to minimise the risk of severe secondary infections occurring. As SAUCHAL16 is a strain that is already circulating in the local community household contacts will not be offered screening or decolonisation.

The study team will maintain strict hand hygiene practices in line with policy at Sheffield Teaching Hospitals and adhere to universal precautions during all study procedures. The challenge agent SAUCHAL16 will be prepared in a dedicated Class II biological safety cabinet and transported to the clinical research suite in a sealed containers in a dedicated temperature controlled Minicooler and a lockable transport box.

### Safety

The STARS study has been designed to minimise the risk to participants, vulnerable contacts and the study team. Common risks for participants in this study relate to study fatigue, recurrent venepuncture, microneedling and biopsy procedures. More specific risks to this human challenge model include – symptomatic *S. aureus* infection and/or invasive and or complicated infection and their sequalae. Additional risks pertain to the side effects of decolonisation and antibiotic treatments.

Risks to study stuff will be mitigated through adherence to strict clinical and laboratory safety precautions during the study. Strategies to protect vulnerable close and occupational contacts are described above.

During the study, the experience and motivations of participants will be recorded. Capturing the insights and experience of participation in a new *S. aureus* skin CHIM is critical to ensure future studies are optimised to minimise the participant burden.

### Governance

An independent Data and Safety Monitoring Committee (DSMC) will provide oversight: monitoring the attack rate and the overall conduct of the study. They will provide ongoing review of the study’s progress and advise on dose escalation or de-escalation based on real time study data. The DSMC will review relevant safety data and advise on whether it is appropriate for the study to continue and challenge further participants. The DSMC will safeguard the interests of study participants and have the right to terminate the study at any time on grounds of participant safety. The study will be conducted in line with Good Clinical Practice guidelines.

### Statistical analysis

A Bayesian continual reassessment method (CRM) will be used to guide the escalation of duration of dose and duration of SAUCHAL16 exposure required to produce local infection in 60-75% of healthy adult participants. The use of CRM has been widely established in cancer drug dose-finding early phase studies and utilised in other CHIM protocols [1,35,36].

CRM uses statistical models to continuously estimate the relationship between dose and outcomes (dose-response estimation) during the trial, and to recommend the next dose closest to the target attack rate (Figure 1). A one-parameter power model will be applied separately at each of the four exposure durations, assuming a monotonic dose–attack-rate relationship within each duration. The next recommended dose will be the one whose posterior estimated attack rate is closest to the target attack rate, while exposure duration remained fixed. This method utilises information from across dose levels, increasing the probability of finding the correct dose over traditional rule-based methods, particularly for limited sample sizes. Detailed model specifications and method comparison can be found in the online supplementary material.

Sample sizes were evaluated through data simulation through 5 scenarios evaluating N=30–70. Simulation results (online supplementary material) showed that accuracy of dose-time selection began to plateau at approximately 50 participants, therefore a maximum sample size of 60 participants is selected to account for a predicted drop-out rate of 10-20%. CRM will be implemented using R package dfcrm version 0.2-2.1. The CRM decision making algorithm for dose-duration finding is further detailed in (Figure 1).

### Limitations

This study aims to characterise the earliest human responses to limited local skin infection in healthy adult volunteers and to limit the extent and severity of participant’s SSTIs treatment will be provided at an early stage in the clinical course. This early treatment and infection termination may limit the full characterisation of the host response to infection seen in clinical settings.

The study has been co-designed with PPIE input throughout plus input from a wide range of stakeholders to ensure participant safety whilst also aiming to obtain meaningful scientific data from local skin infection. A microneedle abrasion approach to creating breaks in the stratum corneum is a novel approach, previously untested in human challenge research but tolerated and accepted in preparatory clinical studies.

Additionally, the design of this CHIM utilises only one *S. aureus* strain and therefore findings may not be fully generalisable to other *S. aureus* strains.

Common to other CHIM, this study is limited by eligibility criteria that focus solely on recruitment of UK healthy adults without preexisting comorbidities [1]. The study has been designed in line with representative inclusion and accessibility principles whilst also ensuring participant safety. The observed responses to *S. aureus* exposure in this cohort may be different and unrepresentative of other populations, namely those most in need of new measures for *S. aureus* infection prevention. However, novel scientific understanding of human responses to *S. aureus* infection via a successful CHIM could be translated into targeted research for vulnerable populations. Additionally, we will be recording participant’s skin type (by individual typology angle), alongside demographic data, due to the potential for differing immune responses related to the immune function of skin melanocytes [37].

## Data Availability

All data, including anonymised clinical metadata will be uploaded to ORDA, a University of Sheffield data repository hosted by Figshare to enable accessibility of data and methods following study completion. Research data will be discoverable by accessing our publications, which will link to the ORDA repository as open access or by email request. All publications will be uploaded to the University of Sheffield open access repository White Rose Research Online.

## ETHICS AND DISSEMINATION

Ethical approval has been granted by the NHS Health Research Authority (North East – Tyne and Wear South Research Ethics Committee, 26/NE/0175). The study is sponsored by Sheffield Teaching Hospitals NHS Foundation Trust and is NHS indemnified. The study is registered with ISRCTN (registration number: ISRCTN38860497).

Key findings will be disseminated to participants, the public and the funder through reports and community engagement activity. The study will additionally be presented at national and international conferences and published in peer-reviewed journals.

## FOOTNOTES

### Authors statement

TCD, WC and NS conceptualised the study idea and design. TCD, MB, OCW and NS coordinated the research protocol. MB prepared the first draft and revisions of the manuscript. TCD, OCW, LU, PH, PL, DS, YN reviewed the manuscript. NS contributed significantly to study set up as project manager. TCD and PH wrote the data analysis plan. YN and XL wrote the statistical analysis plan. TCD and NS acquired the funding. All authors have approved the final version of the manuscript.

## Acknowledgements

We thank Benjamin Marshall and Sophie Hyatt of Clinical Infection Research Group, University of Sheffield for their assistance in the laboratory. We thank Erica Wallis, Adam Smith and Eva Zincone of the Clinical Research and Innovation Office, Sheffield Teaching Hospitals NHS Foundation Trust for critically reviewing the study proposal and materials and aiding study implementation. We thank Simon Danby and Robert Byers of Sheffield Dermatology Research, University of Sheffield for assisting with the protocol design and the skin imaging techniques. We thank Alexander Rothman, Hamza Zafar, Asghar Javid and Athanasios Charampopoulos of Sheffield Teaching Hospitals NHS Foundation Trust for support and guidance with echocardiography. We thank Dr Thomas Paterson of the School Clinical Dentistry, University of Sheffield for creating the bacteria watches.

## Patient and public involvement

Patients and/or the public were involved in the design, or conduct, or reporting, or dissemination plans of this research. Refer to the methods section for further details.

## Patient consent for publication

Not applicable

