## Supplementary material for "Dose-/time- escalation and safety of an outpatient controlled human *Staphylococcus aureus* skin infection model in the United Kingdom: The STARS study protocol": Online Supplementary Materials

**ONLINE SUPPLEMENTARY MATERIAL**

**Online Supplementary Tables**

**Study Objectives and Outcome Measures**

|  | **Objectives:** | **Outcome measures:** |
| --- | --- | --- |
| **Primary:** | Determine the dose (number colony forming units, CFU) of live S. aureus strain SAUCHAL16 and duration of exposure needed to produce local infection in 60-75% of healthy adult volunteers when administered following microneedle epidermal abrasion. | Proportion of participants during 7 days after challenge with evidence of local infection* at the challenge site, confirmed by microbiological testing of surface swab, pus or (micro)biopsy (culture or molecular testing). |
| **Co-primary:** | Assess the safety and tolerability of skin challenge with live S. aureus strain SAUCHAL16. | Proportion of participants reporting:   - Adverse events, - Adverse events of special interest, - SAEs, - Concomitant medication usage as defined in this study protocol,   Based on clinical observation and examination findings, participant recording of solicited and unsolicited symptoms, and blood test results for 7 days before and up to 6 months after challenge. |
| **Secondary:** | **Clinical:** determine the S. aureus infection rate when administered following microneedle epidermal abrasion and challenge in healthy adult volunteers at each dose level/exposure duration. | Proportion of participants during 14 days after challenge at each dose level/exposure duration with any evidence of local infection at the challenge site, including any SIRS score >0, reported symptoms, or recorded visible skin alterations. |
|  | **Clinical:** determine the S. aureus infection rate when administered following microneedle epidermal abrasion and challenge in healthy adult volunteers by baseline S. aureus colonisation status. | Proportion of participants during 7 days after challenge with evidence of local infection* at the challenge site, confirmed by microbiological testing of surface swab, pus or (micro)biopsy (culture or molecular testing). |
|  | **Clinical:** characterise the systemic response to S. aureus infection when administered following microneedle epidermal abrasion and challenge in healthy adult volunteers at each dose level/exposure duration and by baseline S. aureus colonisation status. | Proportion of participants during 14 days after challenge at each dose level/exposure duration and by baseline colonisation status with evidence of systemic signs/symptoms or perturbation of blood test results (full blood count, urea & electrolytes, liver function tests, c-reactive protein). |
|  | **Clinical:** describe the severity of S. aureus infection when administered following microneedle epidermal abrasion and challenge in healthy adult volunteers at each dose level/exposure duration and by baseline S. aureus colonisation status. | Duration of abnormality, median and maximum measurements of symptoms or findings during 14 days after challenge at each dose level/exposure duration and by baseline colonisation status of:   i. local infection (SIRS score, other clinical signs/symptoms, or recorded visible skin alteration), ii. systemic response (any systemic signs/symptoms, or perturbation of blood test results). |
|  | **Clinical:** profile the daily change in signs and symptoms related to S. aureus infection when administered following microneedle epidermal abrasion and challenge in healthy adult volunteers at each dose level/exposure duration. | Per participant recordings of SIRS scores during 14 days after challenge. |
|  | **Microbiological:** compare the microbiological features of S. aureus carriage following microneedle epidermal abrasion and challenge in healthy adult volunteers at each dose level/exposure duration. | Proportion of participants with culture-confirmed growth or molecular detection and burden estimation (by qPCR) of S. aureus from surface swabs collected from site of challenge, or nose, groin and axilla swabs and stool cultures:   - before decolonisation (Days -28, -14, -7), - before challenge (Day 0), - and after challenge (Days 7, 14, 28, 90, 180). |
|  | **Microbiological:** compare the microbiological features of S. aureus infection following microneedle epidermal abrasion and challenge in healthy adult volunteers at each dose level/exposure duration. | Proportion of participants with culture-confirmed growth or molecular detection (qPCR), and median bacterial density (quantified by qPCR) of the challenge strain (SAUCHAL16), in skin microbiopsy samples collected at the point of meeting infection diagnosis. |
|  | **Immunological:** assess early differences in the local host immune response to microneedle epidermal abrasion and S. aureus challenge in healthy adult volunteers at each dose level/exposure duration. | Measurement of cytokines, chemokines, acute-phase reactants in punch biopsy samples collected before challenge and Day 28, and in samples collected at diagnosis of infection. |
|  | **Immunological**: measure the systemic host immune response to S. aureus infection when administered following microneedle epidermal abrasion and challenge in healthy adult volunteers at each dose level/exposure duration. | Assays measuring total, functional, and antigen-specific IgA/IgG, cell-mediated response (including cell phenotyping, antigen-specific cell frequencies, B and T cell repertoire), cyto/chemokine and acute-phase reactants, transcriptome responses in peripheral blood samples (Days 0, 1, diagnosis or Day7, and at Days 14, 28, 90, and 180). |
| **Exploratory:** | **Imaging:** describe features of the local skin architecture by non-invasive imaging before and after S. aureus challenge in healthy adult volunteers at each dose level/exposure duration. | Measurements of the skin by OCT and high-resolution dermatoscopy imaging before challenge and Day 28, and on the day of infection diagnosis, including surface texture, erythema, epidermal thickness, depth/morphology of the superficial vascular plexus, optical attenuation and development/number of microabscesses. |
|  | **Microbiological:** describe the evolution of the skin surface microbial population following challenge | Microbiome and/or high-sensitivity PCR analysis of swabs collected from site of challenge, nose, groin and axilla, before and after challenge (Days -7, 0, 1, 3, 5, 7, 14, 28, 90, 180). |
|  | **Experience:** investigate volunteer willingness to participate in S. aureus challenge studies and their experience of participation. | Qualitative survey data collected prior to challenge, following challenge and in convalescence. |

***Online Supplemental Table 1*.** ***Primary, co-primary, secondary and exploratory objectives and outcomes.*** ** defined as ≥3/5 SIRS signs/ symptoms (blistering, exudate or pus, crusting, erythema/inflammation, itching or pain) with a score ≥1, which must include exudate or pus, and a combined total score ≥4 (0=absent, 1=mild, 2=moderate, 3=severe).*

**Participant Eligibility Criteria: Inclusion Criteria**

Participants must satisfy each of the following criteria to be considered eligible for this study:

| 1 | An informed consent form has been signed and dated by the participant and the Investigator |
| --- | --- |
| 2 | Adults aged between 18 and 55 years inclusive at time of consent. |
| 3 | In good health as determined by: |
| 3a | medical history, |
| 3b | history-directed physical examination, |
| 3c | screening investigations performed (routine laboratory tests, ECG, echocardiography), |
| 3d | and the clinical judgement of the study team. |
| 4 | Willing to be available in Sheffield for all required appointments. |
| 5 | Able and willing (in the study team’s opinion) to comply with all study arrangements, including: |
| 5a | availability for all required appointment windows, |
| 5b | able to use decolonisation treatment as directed, |
| 5c | willing to adhere to infection control precautions. |
| 6 | Willing to allow study staff permission to contact their primary care provider to access medical history and to solicit opinion as to appropriateness for inclusion, where needed. |
| 7 | Willing to allow study staff access to NHS health records as required for study purposes. |
| 8 | Agree to have 24-hour contact with study staff during the 2-week period after challenge and be able to be contactable by mobile phone for the duration of study and until antimicrobial treatment completion. |
| 9 | Have internet access to allow completion of the eDiary and real-time safety monitoring. |
| 10 | Agree to avoid using medicated treatments (including shampoo and shower gel) until advised by a study doctor or until 14 days after challenge. |
| 11 | Agree to provide their National Insurance/Passport number for the purposes of TOPS registration and for payment of reimbursement expenses. |

***Online Supplemental Table 2****. Study Inclusion Criteria.*

**Participant Eligibility Criteria: Exclusion Criteria**

Participants will not be considered eligible for this study if any of the following apply:

|  | **Clinical History** |
| --- | --- |
| 1 | History or evidence of organ dysfunction which could interfere with trial conduct or completion, including but not restricted to: |
| 1a | cardiovascular disease, including diagnoses of valvular heart disease, hypertension, or previous episode(s) of infective endocarditis, |
| 1b | respiratory disease, |
| 1c | haematological disorders including anaemia felt to be clinically significant by the study team. |
| 1d | endocrine disease, including known or suspected diabetes mellitus, |
| 1e | renal or bladder disease, |
| 1f | autoimmune and metabolic disease, |
| 1g | psychiatric illness requiring in-patient stay or assessment, |
| 1h | known or suspected drug or alcohol dependence, |
| 1i | infectious disease, including personal or family history of severe infections including S.aureus, |
| 1j | acute or chronic dermatologic conditions, including eczema, psoriasis, folliculitis, vitiligo atopic dermatitis and/or keloid scar formation. |
| 2 | Any genetic, inherited or acquired predisposition that may alter the immune response to S. aureus infection, including a personal or family (first-degree relative) history including severe or invasive staphylococcal infection, Hyper-IgE (Job’s) syndrome (HIES), Chediak-Higashi syndrome, or Wiskott-Aldrich syndrome, IRAK-4 or MYD-88 deficiency, chronic granulomatous disease, HIV infection. |
| 3 | Presence of implants (except for dental implants) or prosthetic material. |
| 4 | Family history in 1st degree relative ≤50 years of age of aneurysmal disease, valvular heart disease, or sudden cardiac or unexplained death. |
|  | **Measurements and investigations** |
| 5 | Weight less than 50kg and/or a Body Mass Index (BMI) ≤18kg/m2 or ≥30kg/m2. |
| 6 | Venous access deemed inadequate for the phlebotomy demands of the study. |
| 7 | Scars or tattoos over or near the site of challenge. |
| 8 | Detection of abnormal results from screening investigations including blood biochemistry, haematology, immunology and urinalysis i.e. grade 1 abnormality or above. Protocol APPENDIX 6: Grading severity of laboratory results unless deemed not clinically significant and approved by the Principal Investigator. |
| 9 | 12-lead electrocardiogram recording with clinically relevant abnormalities, including a prolonged correct QT interval (QTc >450 milliseconds) as judged by a study physician/PI. |
| 10 | Echocardiography demonstrating evidence of structural cardiac abnormalities, in particular relating to valve dysfunction, including hypertrophic cardiomyopathy, rheumatic heart disease, mitral valve prolapse (with regurgitation) and/or mitral annulus calcification, aortic valve disease (regurgitation, stenosis and/or sclerosis), congenital cardiac disease, including aortic stenosis, bicuspid aortic valve, pulmonary stenosis, ventricular septal defect, and patent ductus arteriosus. |
|  | **Medications and interventions** |
| 11 | Taking medication, including analgesia, anti-inflammatories or antibiotics that may affect the study integrity, symptom reporting or interpretation of the study results. |
| 12 | Receipt of blood or blood products, or loss (including blood donations) of ≥550 mL or more of blood during the 3 months prior to the planned date of challenge or planned during the 3 months following the final visit. |
| 13 | Contraindication to use of: |
| 13a | study decolonisation treatment, mupirocin (or naseptin) nasal ointment, chlorhexidine (or octenisan) washes, |
| 13b | study antimicrobial/antibiotic treatment, hydrogen peroxide or fusidic acid cream, flucloxacillin or clarithromycin (for those who report penicillin allergy). |
| 14 | Scheduled elective surgery or other programmed procedures requiring general anaesthesia during the study period. |
|  | **General** |
| 15 | People of childbearing potential (which excludes those who have undergone surgical sterilisation or are post-menopausal) who have a positive urinary pregnancy test at screening or prior to challenge or who are unwilling to use effective contraception from 21 days prior to 28 days after the challenge. |
| 16 | Full-time, part-time, or voluntary occupations involving: |
| 16a | clinical healthcare work (with direct patient contact), |
| 16b | direct contact with young children (defined as those attending pre-school groups or nursery, or those aged <2 years), or other clinically vulnerable children or adolescents. |
| 17 | Close household contact with: |
| 17a | Young children (defined as those attending pre-school groups or nursery, or those aged <2 years), |
| 17b | Any individual with severe immunocompromise, |
| 18 | Adults over the age of 55 years. |
|  | **Other** |
| 19 | Any employee of the sponsor or research site personnel directly affiliated with this study or their immediate family members. |
| 20 | Any other reason that the Investigator considers makes the potential participant unsuitable for inclusion into the study. |
| 21 | Participants with no knowledge of their family history. |

***Online Supplemental Table 3****. Study Exclusion Criteria.*

**Participant Eligibility Criteria: Temporary Exclusion Criteria**

Participants meeting any of the following temporary exclusion criteria on the day of challenge will be deferred to a later date as agreed by the study team and Principal Investigator.

| 1 | Significant acute or acute-on-chronic infection within the previous 7 days or have experienced fever (>37.5°C) or subjective febrile symptoms within the previous 3 days (even with a negative COVID-19 test). |
| --- | --- |
| 2 | History of any antibiotic therapy during the previous 5 days. |
| 3 | Any systemic corticosteroid (or equivalent) treatment in the previous 14 days, or for more than seven consecutive days within the past 3 months. |
| 4 | Receipt of a vaccine in preceding 28 days or plan to receive a vaccine within 28 days following challenge. |

***Online Supplemental Table 4****. Temporary exclusion prior to challenge.*

**Sample Collection Plan**

| **STUDY PHASE** | **Visit number** | **Visit day (window)** | **Urinary pregnancy test/ dipstick** | **Blood sample – screening** | **Carriage swabs*** | **Carriage stool sample** | **Microbiome (Staph aureus PCR) swabs‡** | **Flocked PCR swab**** | **Punch biopsy samples** | **Micro-biopsy samples§** | **Blood sample – safety¶** | **Blood sample - research** | **Blood culture#** | **Swab/**  **aspiration of pus** |
| --- | --- | --- | --- | --- | --- | --- | --- | --- | --- | --- | --- | --- | --- | --- |
| **SCREENING** | **1** | **≤120** | X | X\|\| | X | X |  |  |  |  |  |  |  |  |
| **PRE-CHALLENGE** | **2a** | **-28** |  |  | X |  |  |  |  |  |  |  |  |  |
|  | **2b** | **-14** |  |  | X |  |  |  |  |  |  |  |  |  |
|  | **2c** | **-7** |  |  | X | X | X |  | X | X |  |  |  |  |
| **CHALLENGE** | **3** | **0** | X |  | X† | X | X^ | X |  |  | X | X |  |  |
|  | **4** | **6h** |  |  |  |  |  |  |  |  |  |  |  |  |
|  | **5** | **1 (±3h)** |  |  |  |  |  | X | X | X |  | X | X | X |
|  | **6** | **2 (±3h)** |  |  |  |  |  |  |  |  |  |  |  |  |
|  | **7** | **3 (±3h)** |  |  |  |  |  | X |  |  | X |  |  |  |
|  | **8** | **4 (±3h)** |  |  |  |  |  |  |  |  |  |  |  |  |
|  | **9** | **5 (±3h)** |  |  |  |  |  | X |  |  | X |  |  |  |
|  | **10** | **6 (±3h)** |  |  |  |  |  |  |  |  |  |  |  |  |
|  | **11** | **7 (±3h)** |  |  | X† |  | X | X |  |  | X | X |  |  |
| **FOLLOW-UP** | **12** | **14 (±1d)** |  |  | X† | X |  | X |  |  | X |  |  |  |
|  | **13** | **28 (±2d)** |  |  | X | X | X | X | X | X |  | X |  |  |
|  | **14** | **90 (±5d)** |  |  | X | X | X |  |  |  |  | X |  |  |
|  | **15** | **180 (±14d)** |  |  | X | X | X |  |  |  |  | X |  |  |

***Online Supplemental Table 5. Sample Collection Plan****.*

| * | *Carriage swabs: nose, groin, axilla.* |
| --- | --- |
| † | *Carriage swabs: nose, groin, axilla, and challenge site (moistened).* |
| ‡ | *Microbiome swabs: nose, groin, axilla.* |
| ^ | *Microbiome swab: challenge site (post challenge administration).* |
| § | *Microbiopsy: samples collected – minimum one up to three for molecular/PCR detection of S. aureus.* |
| ¶ | *Blood sample – safety: FBC, U+E, LFTS, CRP (NHS).* |
| # | *Paired BACTEC blood culture bottles (NHS).* |
| \| | *Screening tests: ESR (erythrocyte sedimentation rate), HbA1c (glycated haemoglobin).* |
| * | *PCR (flocked) swabs collected from anterior nose and (moistened) from challenge site.* |

**STATISTICAL ANALYSIS**

**Continual Reassessment Method (CRM)**

*p*_i_=*π*_i_*^exp^*^(α)^

π_i_ – skeleton: prior guess of the attack rate at different dose levels

α - model parameter shapes dose-response relationship *^†^*

*p*: predicted attack rate (posterior estimate) at each dose, is the combination of skeleton and observed attack rate through the parameter α

*^†^Prior distribution: Normal (mean = 0, variance = 1.34). With no empirical basis to specify a more informative prior, a normal prior variance of 1.34 was used to provide a weakly informative prior while allowing accumulating trial data to dominate inference.*

***Figure 1.*** *Dose (D) and exposure-duration (T) combinations. Each value represents the skeleton (prespecified attack-rate probability) for that combination. Bold indicates the presumed target combination [13]; green indicates combinations with prior attack rates within the acceptable 60–75% range;*

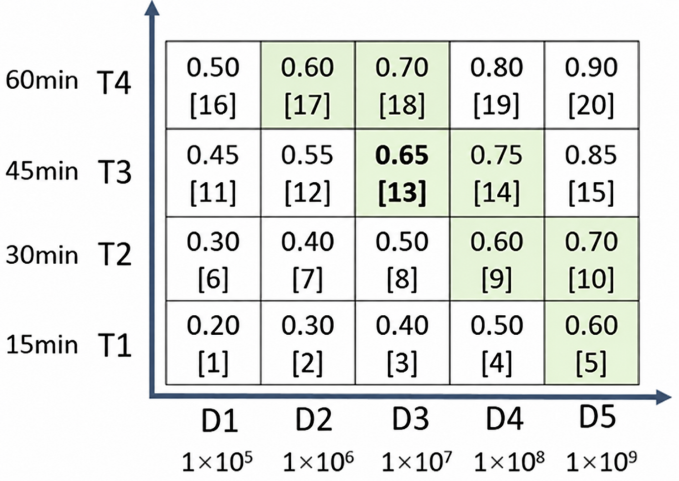

Four independent CRMs will be applied separately at each of the four exposure durations, assuming a monotonic dose–attack-rate relationship within each duration:

- Combination coding: ordinal 1-20;
- Cohort Size: 5 participants each time
- Allocation rule: CRM recommends the dose with posterior attack rate closest to the target, while exposure duration remained fixed
- Dose-skipping rule: Dose skipping is permitted while exposure duration remains fixed. If the posterior estimated attack rate at the lowest dose for the current duration exceeds 75%, or that at the highest dose falls below 60%, the design may allow to switch to another exposure duration while retaining the same dose
- Early-stopping rule: If 3 consecutive dose-cohorts lead to same dose-time combination recommendation, stop early for success.

**Statistical Simulation**

A data simulation analysis compared three methods for identifying a dose–duration combination with an attack rate of 60–75% (target: 67.5%): a rule-based design, the CRM, and the partial-ordering CRM (POCRM). Cohorts comprised five participants. The maximum sample size was 50 for the initial method comparison; sample sizes of 30–70 were subsequently evaluated for the selected method.

- Rule-based design

Decisions to escalate, remain at the current combination, or de-escalate depend solely on the observed attack rate at that combination, under the assumption that longer exposure increases the attack rate (AR). No dose–response model is fitted. The combination is increased by two levels if AR= 0%, increased by one level if 0% < AR < 60%, maintained if 60% ≤ AR ≤ 75%, decreased by one level if 75% < AR < 100%, and decreased by two levels if AR = 100%.

- CRM design, as described in the above section
- Partial-Ordering Continual Reassessment Method (POCRM)

POCRM extends CRM to a grid of 20 combinations while accounting for uncertainty in the ordering of their infection probabilities. Twelve feasible orderings were assigned equal prior weights: six assumed increasing attack rates with longer exposure (from combination [1] to [20]), and six assumed decreasing attack rates with longer exposure (from combination [16] to [5]), reflecting the possibility of bacterial loss of viability over time. After each cohort, the model updates the posterior probability of each ordering using accumulated outcomes, selects the most probable ordering and recommends the combination with an estimated attack rate closest to the target.

The 5 simulation scenarios selected for method comparison included:

- 1.1: Time will increase AR, and the true combination for producing the AR required will be [20], i.e. the highest dose level (D5, 1x10^9^ CFU) and the longest duration of Time (T4, 60 minutes)
- 1.2: Time will increase AR, but the true combination for producing the AR required will be [8], i.e. met sooner at moderate dose level (D3, 1x10^7^) and moderate Time duration (T2, 30 minutes)
- 2.1: Time has no impact on AR, and the true combination for producing the AR required will be [4], i.e. a moderate to high dose (D4, 1x10^8^ CFU)
- 2.2: Time has no impact on AR beyond 30 minutes (for example, due to closure of the microneedle pores), and the true combination for producing the AR required will be at [7], i.e. a low to moderate dose (D2, 1x10^6^ CFU) and moderate Time duration (T2, 30 minutes)
- 3.1: Time will decrease AR (for example due to loss of bacterial cell viability), and the true combination for producing the AR required will be at [16], i.e. a low dose (D1, 1x10^5^ CFU) and a long time duration (T4, 60 minutes).

The performance of methods was summarised across 1000 times of simulations by:

1. Probability of Correct Selection (PCS) – Accuracy: Proportion of trials where the combinations are within target range 60%-75% is correctly identified;

2. Realised sample size: Summarised by Median (Q1, Q3), and [Min, Max]

Simulation result (**Figure 2**) showed that CRM achieved a higher PCS than both the rule-based design and POCRM in three of five scenarios where attack rates increased with duration and in two of three scenarios where duration had no effect. POCRM outperformed both the rule-based and CRM designs in two of four scenarios where attack rates decreased with duration, consistent with its ability to accommodate alternative orderings.

***Figure 2****.* ***Results of statistical simulation model****. The purple dots represent the accuracy of three designs, and the boxes represent median (IQR) sample sizes of each method under the 5 specified scenarios.*

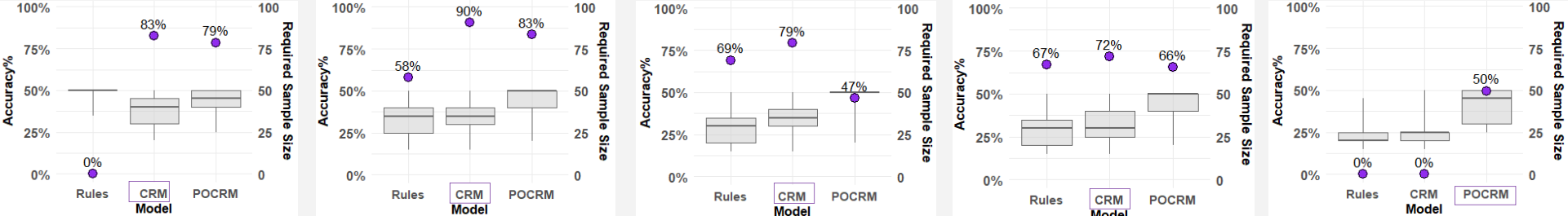

The CRM was taken forward for evaluation across sample sizes. Scenario-specific accuracy (**Figure 3**) generally began to plateau at approximately 50 participants; therefore, a sample size of 50 was recommended under the simulated conditions.

***Figure 3.*** *Combination recommendation accuracy across total sample sizes and scenarios*

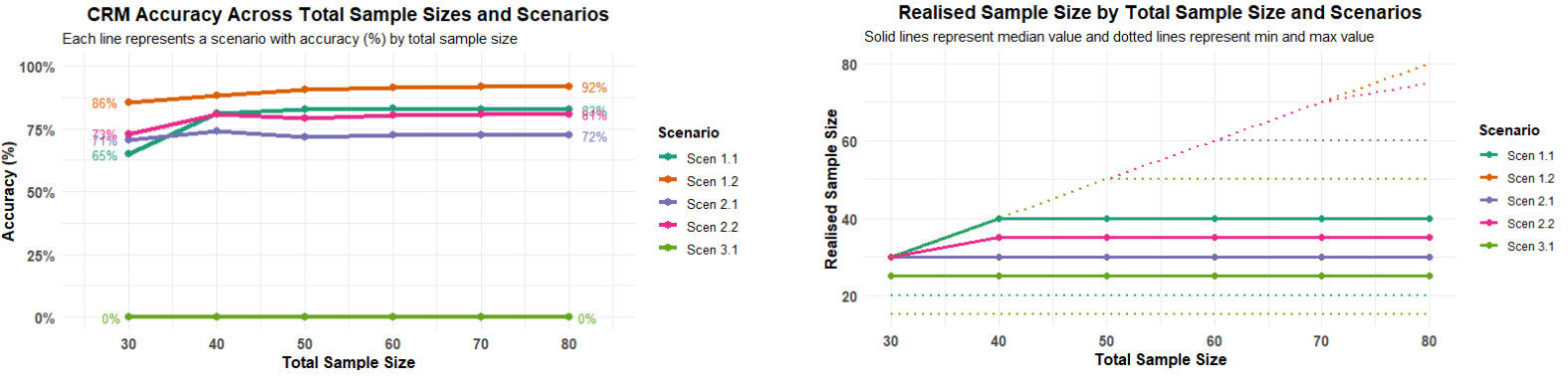
